# Development-Aware Unsupervised Domain Adaptation for 3D Whole-Brain Fetal MRI Segmentation with Transient Structures

**DOI:** 10.64898/2026.12.01.26369453

**Authors:** Xinliu Zhong, Ruiying Liu, Chuan Huang, Amy R. Mehollin-Ray, Adam E. Goldman-Yassen, Jonathan Posner, Yun Wang

## Abstract

Accurate segmentation of fetal brain MRI is essential for quantifying in utero neurodevelopment, yet remains challenging for three reasons: fetal anatomy and tissue contrast change rapidly and nonlinearly with gestational age (GA); transient compartments of the telencephalic wall, including the subplate, intermediate zone, and ganglionic eminence, lack stable postnatal counterparts and undergo substantial changes in morphology and appearance; and fetal MRI exhibits considerable domain shifts across imaging sites, scanners, and acquisition protocols. Existing methods often fail to explicitly model these developmental dynamics or require target-domain annotations and subject-specific refinement, limiting their generalizability. We propose a development-aware unsupervised domain adaptation (UDA) framework that incorporates GA throughout a 3D whole-brain segmentation pipeline. Our ViT encoder is self-supervised via masked image reconstruction and GA pretext tasks, then augmented with a mask-aware 3D ViT-Adapter for fine boundary detail. During adaptation, a GA-Gate module calibrates output logits with developmental priors within a teacher-student framework, encouraging developmentally plausible pseudo-labels. Using labeled supervision only from the public GA-indexed CRL-2025 atlas, our method adapts to unlabeled target scans without any manual annotation – to our knowledge, the first UDA framework to segment these transient fetal brain compartments. Across two independent fetal MRI cohorts, our method improves overall Dice by 15.1 points, reduces HD95 by 61.4%, and cuts topological error by 65.1% relative to the strongest baseline. It also achieves the lowest Wasserstein transport distance to age-matched atlas tissue intensity distributions, confirming robust developmental consistency across the second and third trimesters.

## 1. Introduction

Accurate fetal brain segmentation in MRI is essential for quantifying *in utero* neurodevelopment [18]. Volumetric and morphometric measures derived from these segmentations inform the detection of developmental disorders and guide prenatal clinical decision-making [34]. A typical fetal MRI exam acquires multiple T2-weighted single-shot fast spin-echo stacks in orthogonal orientations [34], which slice-to-volume reconstruction (SVR) methods (*e*.*g*., SVRTK [9], NeSVoR [35]) fuse into a single, high-resolution isotropic 3D volume.

Segmenting this reconstructed volume, however, still falls to manual delineation in clinical practice, which is time-consuming and suffers from high inter-rater variability, making automated segmentation an urgent need. Yet automating this task is harder than adult or single-organ segmentation: methods built for the relatively mature, stable anatomy of postnatal brains generalize poorly here. Fetal brain appearance changes rapidly across gestation, nowhere more visibly than in its transient compartments, which make its structure a moving target with real clinical stakes; these compartments are also thin, leaving little margin for the spatial imprecision that coarse feature representations introduce. The subplate guides thalamocortical wiring before peaking around 26–30 weeks’ gestation [13], then regresses [30]. The ganglionic eminence shrinks to as little as 31 mm^3^ by late gestation [8], with its own narrow developmental window. Meanwhile the intermediate zone matures into white matter [25] and the cortical plate matures into cortex by approximately 32 GA, so a model that assumes a static label space is mis-specified for this domain (Fig. 1A). The training data is a moving target too. Clinical cohorts are collected across specialized centers with heterogeneous scanners and protocols, and the resulting domain shift is well known to degrade segmentation when no similar data appears in training [10] (Fig. 1B). Supervised methods [5, 12] address this only by collecting and labeling data at every new site, which does not scale.

**Figure 1.**
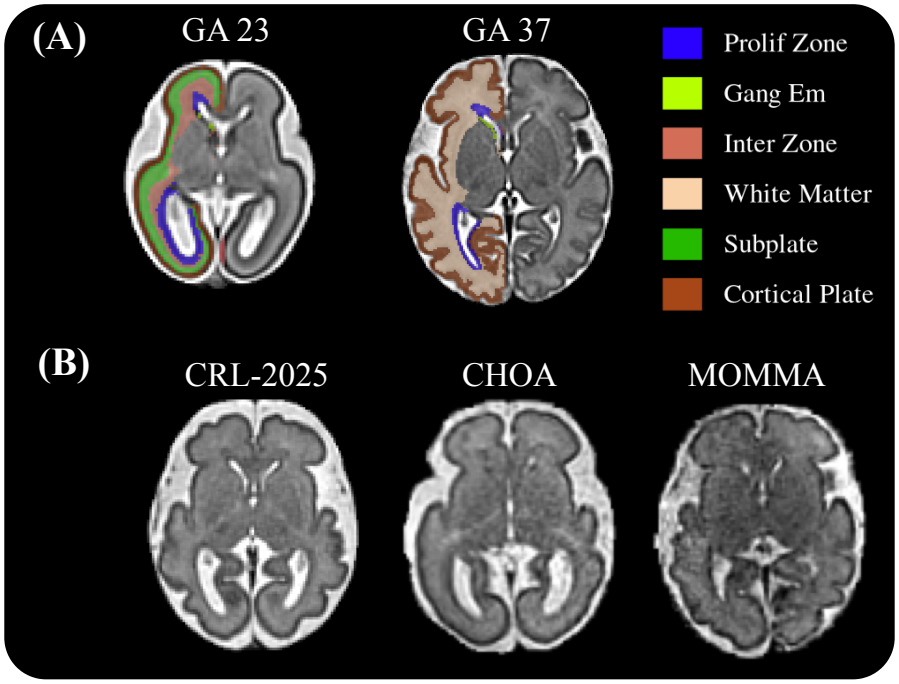
Motivating challenges. **(A)** Brain appearance depends strongly on GA, and transient compartments (proliferative zone, ganglionic eminence, subplate) emerge and resolve within weeks (GA 23 vs. GA 37 shown, from the CRL-2025 atlas [3]). **(B)** At the same GA (31 weeks), brain appearance looks markedly different across acquisition sites (CRL-2025 dataset, CHOA, MOMMA), reflecting cross-site domain shift.

Unsupervised domain adaptation (UDA) is the established fix for the second problem, adapting a model from unlabeled target scans instead of newly labeled data at every site [36, 40]. It does not, however, solve the first: a compartment’s expected extent, or even its existence, changes systematically with gestational age, yet no UDA method treats GA as a modeling signal. The FeTA challenge organizers observed this cost directly: cortical segmentation accuracy varies with GA because the transient subplate disappears during cortical maturation, yet because FeTA never labels the subplate itself, this surfaces only as elevated error on non-transient tissues, and none of the participating teams used the GA metadata FeTA provides as network input [20].

We close both gaps with a single **development-aware** framework: gestational age conditions representation learning and pseudo-label generation throughout a UDA pipeline. A 3D ViT encoder is first self-supervised from scratch on an unlabeled multi-site fetal brain cohort (*n* ≈ 1,300) via joint masked volumetric reconstruction and continuous-ordinal GA pretext tasks, enabling it to learn *when* it is looking as well as *what* it is looking at. A mask-aware ViT-Adapter [6] then recovers the fine spatial detail that patch tokenization discards. Finally, during adaptation, a **GA-Gate** module calibrates teacher–student pseudo-labels to respect the developmental schedule, suppressing structures that have not yet appeared or have already resolved. Our only supervision is CRL-2025 [3], a public GA-indexed atlas; no target scan is ever manually labeled for training.

We validate our approach on two independent fetal MRI datasets (CHOA, MOMMA) with manually annotated transient compartments, across the second and third trimesters. Our contributions are three-fold:

- A **development-aware** UDA framework that shapes representation learning via **GA pretext tasks** and conditions pseudo-label generation via a **GA-Gate** module, paired with a mask-aware adapter for leakage-free fine-structure recovery.
- The first segmentation of transient fetal brain compartments (subplate, intermediate zone, ganglionic eminence) in clinical MRI without any manually labeled target-domain training data, to our knowledge.
- State-of-the-art results on two independent clinical cohorts, with 15.1 points overall Dice improvement, 61.4% relative HD95 reduction, and 65.1% topological error (ED) reduction over the strongest baselines, alongside the lowest Wasserstein distance to atlas distributions across the second and third trimesters.

## 2. Related Work

### 2.1. Fetal Brain Segmentation: Static Schemes vs. Transient Zones

Spatiotemporal (4D) fetal brain atlases [3] construct population-weighted normative representations of the developing brain, providing standardized reference spaces that capture *in utero* neurodevelopmental trajectories and transient laminar remodeling. Classical multi-atlas segmentation (MAS) [3] registers scans to age-matched templates and fuses propagated labels, respecting GA schedules but at prohibitive test-time cost (~10 min/subject), vulnerable to registration failure, and unable to exploit unlabeled multi-site cohorts. Dual-branch AtlasSeg [34] feeds age-matched templates alongside the scan for spatial guidance, yet remains fully supervised on 7-tissue coarse classes without domain adaptation and still requires paired atlas inputs at inference. Conditional generative frameworks (*e*.*g*., CFBA [28]) synthesize age-conditioned templates with integrated diffeomorphic registration, but remain source-only and collapse on fine-grained, underrepresented classes (*e*.*g*., transient compartments; Sec. 4.2); prompt-guided FeTal-SAM [39] likewise needs per-case atlas registration at inference while lacking developmental conditioning.

Supervised deep networks enable fast, registration-free segmentation (nnU-Net [12], SegResNet [17], DynUNet [5], the DynUNet-based FetalSEG [3]), but operate on static label spaces confined to coarse, non-transient classes, following benchmarks such as the 7-tissue FeTA taxonomy [20] that exclude transient compartments entirely. In contrast, BOUNTI-TR [24] extends BOUNTI [29] with 3 transient regions (subplate, ventricular zone, ganglionic eminence), and FetGEs [8] targets the ganglionic eminence alone; both remain fully supervised on single-site data without GA-conditioning or domain adaptation. No prior method combines GA-awareness with the ability to exploit unlabeled multi-site data for joint, whole-brain segmentation of both non-transient tissues and transient laminar zones.

### 2.2. Self-Supervised Pretraining & Spatial Adaptation in Medical ViTs

Masked image modeling (3D MAE [11, 40]) has emerged as a powerful self-supervised paradigm for learning robust volumetric anatomical representations from unlabeled medical imaging. However, standard vision transformer patch tokenization discards high-frequency boundary cues, causing severe performance drops on delicate millimeter-thin laminar structures. Spatial adapters (*e*.*g*., ViT-Adapter [6]) restore multi-scale CNN-like inductive biases via deformable attention, but assume fully observed, dense inputs – an assumption masked pretraining violates [27, 32], with no reported fix for 3D medical volumetric masking.

### 2.3. Unsupervised Domain Adaptation & Developmental Priors

Unsupervised domain adaptation (UDA) addresses multi-center scanner and protocol shifts without target-domain annotations, via teacher–student self-training (ASC [36]), source-free pseudo-labeling (UPL-SFDA [33], MAPSeg [40]), test-time adaptation (TENT [31]), or synthetic domain randomization (FetalSynthSeg [37]). All of these methods assume a static label space: pseudo-labels are only as reliable as the assumption that target-domain tissue distributions match the source’s fixed class definitions. In fetal MRI that assumption breaks down across gestation, producing pseudo-label confirmation bias [2] such as hallucinating subplate tissue at late gestation, after it has already regressed. No existing UDA framework treats gestational age as an active developmental constraint [20, 38]; we close this gap by directly conditioning representation learning and pseudo-label generation on developmental age.

## 3. Proposed Method

### 3.1. Overview and Problem Formulation

Fetal brain development follows a strict chronological timeline: transient fetal zones (*e*.*g*., subplate, intermediate zone, ganglionic eminence) emerge, peak, and dissolve. Annotating them demands developmental expertise even at one site, and clinical cohorts span multiple centers with mismatched protocols, making dense multi-site annotation intractable. We formulate this joint challenge as a **development-aware unsupervised domain adaptation (UDA)** problem.

Formally, let 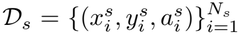 denote the labeled source domain derived from a 4D spatio-temporal fetal atlas (*e*.*g*., CRL-2025 [3]), where 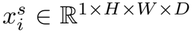 is a 3D MRI volume, 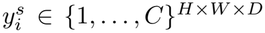 is its corresponding voxelwise segmentation across *C* tissue classes (encompassing both non-transient brain tissues and transient compartments), and 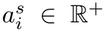 denotes the gestational age in weeks. We are further provided with an extensive pool of unlabeled clinical volumes 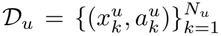 acquired across heterogeneous clinical sites and scanner protocols, each with known gestational age 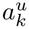 but no manual segmentation. The target adaptation domain 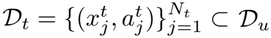 represents the unlabeled clinical cohort of interest. Our objective is to learn a domain-invariant segmentation model *f*_*θ*_ : *x* ↦ *ŷ* that generalizes accurately to *D*_*t*_ by leveraging gestational age as an explicit developmental prior throughout representation learning and cross-domain transfer.

As illustrated in Fig. 2, the proposed framework operates in two synergistic stages supported by an anatomically grounded architecture: (i) **Stage 1: Dual-Scale Development-Aware Pretraining** (Sec. 3.2), which jointly encodes local fine anatomy and whole-brain developmental chronology; (ii) **Stage 2: GA-Gated Teacher–Student Domain Adaptation** (Sec. 3.3), which dynamically injects logit-space developmental priors into cross-domain self-training to suppress invalid pseudo-labels; (iii) **Mask-Aware 3D ViT-Adapter** (Sec. 3.4), which equips the backbone with leakage-free multi-scale spatial representations essential for resolving millimeter-thin transient structures.

**Figure 2.**
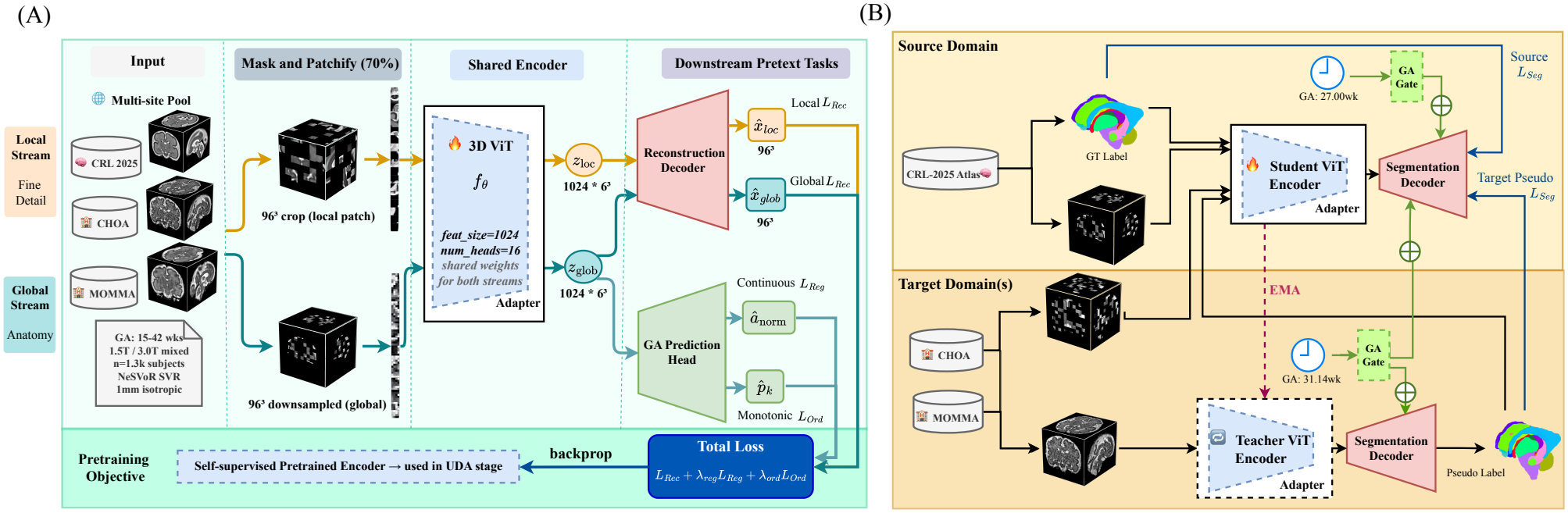
Overview of the proposed development-aware UDA framework. **(A) Stage 1: GA-Aware Self-Supervised Pretraining** (Sec. 3.2): a shared 3D ViT encoder jointly reconstructs masked anatomy and predicts gestational age from local and global volumetric views. **(B) Stage 2: GA-Gated Teacher–Student Domain Adaptation** (Secs. 3.3 to 3.5): the Mask-Aware 3D ViT-Adapter-augmented student adapts to unlabeled target scans via an EMA teacher whose logits are calibrated by the GA-Gate to suppress developmentally implausible pseudo-labels.

### 3.2. Dual-Scale Development-Aware Pretraining

Standard self-supervised visual pretraining paradigms treat volumetric inputs purely as static spatial signals. However, fetal neurodevelopment entails simultaneous microstructural differentiation and macrostructural organogenesis. To capture this duality, we design a dual-stream self-supervised pretraining framework from scratch on a standard 3D ViT backbone (embedding dim *D* = 1024, depth *L* = 24, patch size *P* = 16), jointly optimized via masked volumetric autoencoding and continuous-ordinal developmental pretext tasks (Fig. 2A).

#### Dual-scale masked volumetric reconstruction

Transient fetal compartments often manifest as delicate, millimeter-scale laminar zones spanning narrow spatial cross-sections, while their global morphology is constrained by whole-brain geometry. To capture features across these disparate scales, each pretraining volume *x* ∈ *D*_*u*_ is decomposed into two co-registered inputs: a high-resolution local crop 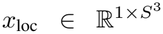 preserving fine boundary details, and a downsampled global view 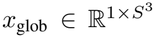 capturing holistic brain anatomy. Following masked autoencoding [11], each view is partitioned into non-overlapping 3D patches of size *P* ^3^, and a stochastic binary mask *M* ∈ {0, 1}^*N*^ is applied at a high masking ratio *r*. Unmasked patch tokens are processed by the shared 3D ViT encoder *f*_*θ*_, yielding latent representations *z*_loc_ and *z*_glob_. A lightweight convolutional decoder reconstructs the masked voxel values under an *ℓ*_2_ patch reconstruction objective:

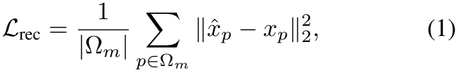

where Ω_*m*_ denotes the set of masked patch indices across both local and global streams, and 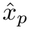 is the reconstructed voxel patch. Minimizing *ℒ*_rec_ prevents the network from learning trivial local intensity heuristics, compelling the encoder to infer thin laminar structures from long-range anatomical context.

#### Continuous-ordinal developmental pretext tasks

While masked reconstruction instills spatial understanding, it lacks awareness of the temporal developmental trajectory. Because gestational age is an intrinsic attribute of the entire fetus rather than a localized patch, we attach an attentive pooling head to the global-view latent *z*_glob_ and formulate a dual continuous-ordinal objective. First, continuous GA regression is formulated via a Smooth-*L*_1_ loss on normalized age *a*_norm_ = (*a* − *µ*_*a*_)*/σ*_*a*_:

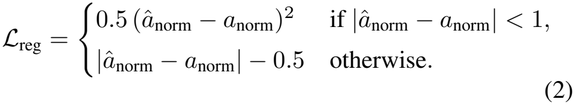

Because regression treats deviations symmetrically without encoding the sequential progression of developmental milestones, we pair it with a monotonic ordinal classification task [4]. We partition gestation into *K* ordered intervals via thresholds 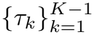, where the network predicts cumulative binary transition probabilities 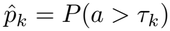:

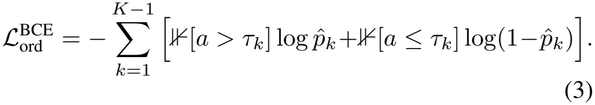

To enforce the physiological constraint that crossing later developmental thresholds strictly implies having crossed earlier ones 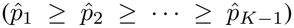, we introduce a monotonic rank penalty:

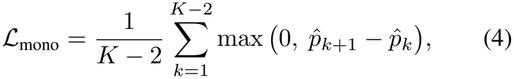

yielding the total ordinal objective 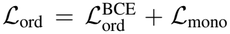. The composite pretraining objective is defined as:

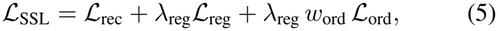

where *λ*_reg_ and *w*_ord_ balance continuous precision and monotonic temporal consistency.

### 3.3. GA-Gate: Developmentally-Gated Domain Adaptation

With this GA-aware encoder pretrained (Sec. 3.2), we adapt it to the unlabeled clinical cohort *D*_*t*_ via teacher–student self-training. Such self-training [26, 36] is susceptible to confirmation bias [2], where domain shifts cause the teacher to generate biologically implausible pseudo-labels. In fetal brain segmentation, this manifests as developmental contradictions, such as predicting prominent subplate tissue in near-term fetuses after physiological regression [13, 20, 30].

#### GA-Gate as Bayesian log-odds calibration

To resolve this fundamental limitation, we introduce the **GA-Gate**, which injects a learned gestational age prior directly into the classifier’s output logit space during cross-domain adaptation (Fig. 2B). Formally, let logit_*c*_(*v*) denote the raw decoder logit for class *c* at voxel *v*. The GA-Gate computes a time-dependent existence probability vector *g*(*a*) ∈ (0, 1)^*C*^ via a lightweight non-linear mapping:

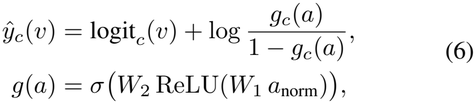

where *σ*(·) denotes the sigmoid function, and *W*_1_, *W*_2_ are learned projection weights initialized such that *g*(*a*) = 0.5 at initialization (yielding zero log-odds bias).

#### Probabilistic interpretation

This is a principled Bayesian calibration [16] (there, a fixed class-frequency prior; here, a learned, GA-conditioned one): adding a log-odds prior to the logit is equivalent to multiplying the class probability by the odds ratio 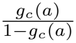 before softmax normalization, so predictions are reweighted by developmental plausibility while gradients still flow end-to-end through the gate.

#### Temporal EMA teacher and pseudo-labeling

The teacher network 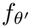 is updated as an exponential moving average of the student parameters, *θ*^′^ ← *τθ*^′^ + (1 − *τ*)*θ* [26], with *τ* ∈ [0, 1) following a progressive momentum schedule. Unlabeled target volumes 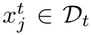 are processed by the GA-gated teacher to generate pseudo-labels 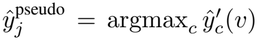, which supervise the student via cross-entropy:

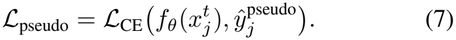

### 3.4. Mask-Aware 3D ViT-Adapter for Fine-Structure Recovery

The encoder *f*_*θ*_ used throughout both stages is a Vision Transformer, which excels at capturing global representations but whose rigid patch tokenization (16^3^ voxels) discards high-frequency spatial details – detrimental for delineating subtle laminar boundaries with minimal cross-sectional thickness. To recover dense spatial representations without prohibitive full fine-tuning, we equip *f*_*θ*_ with a parameter-efficient **Mask-Aware 3D ViT-Adapter** (Fig. 3).

**Figure 3.**
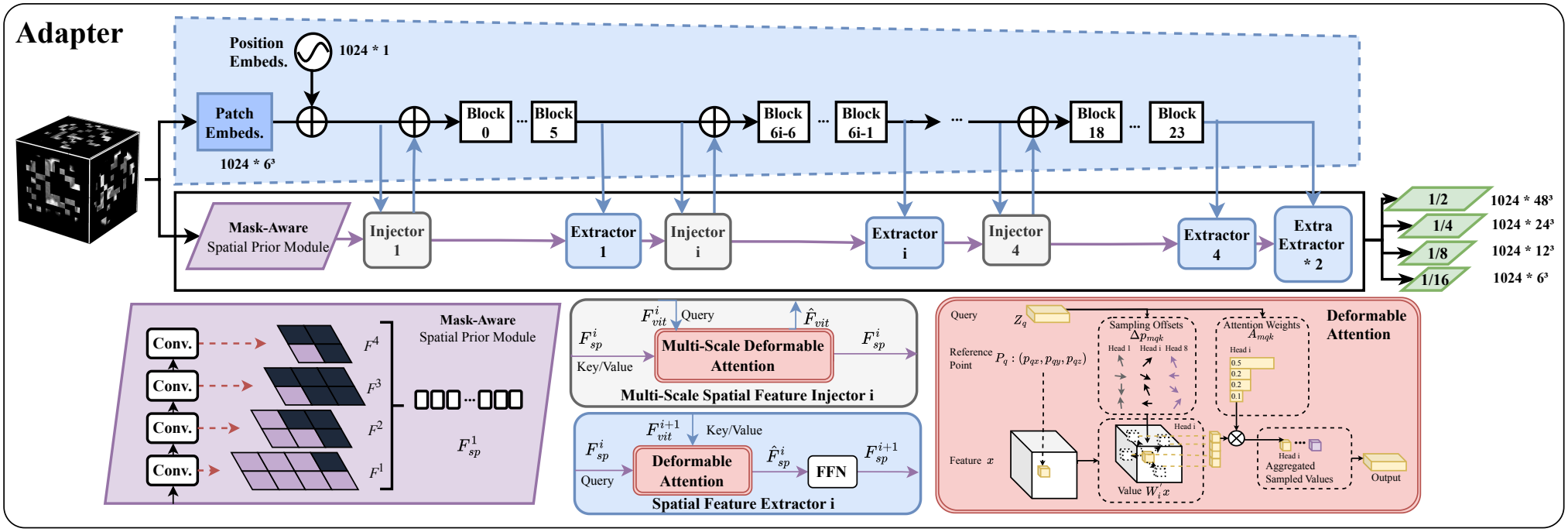
Architectural details of the Mask-Aware 3D ViT-Adapter. Its spatial prior module erodes the observation mask at each of four scales (1*/*2, 1*/*4, 1*/*8, 1*/*16), so masked voxels never contaminate valid spatial priors. Injectors and Extractors then exchange spatial and ViT features across transformer blocks, and the resulting multi-scale pyramid is decoded by an FPN.

#### Mask-Aware Spatial Prior Module

Standard vision adapters [6] assume fully observed dense inputs. Under masked autoencoding and self-training regimes, however, input *x* is subjected to stochastic binary masking *M* ∈ {0, 1}^*H*×*W* ×*D*^. Standard strided convolutions or continuous interpolations cause severe *information leakage* [27, 32], where masked voxels contaminate unmasked spatial priors through expanding receptive fields. To address this, the module propagates the active observation mask through the four-scale convolutional hierarchy *c*_1_, …, *c*_4_ (Fig. 3) using strict receptive-field mask erosion:

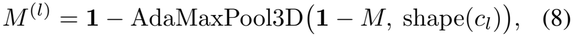

for hierarchical levels *l* ∈ {1, 2, 3, 4}. Eq. (8) guarantees that a downsampled spatial prior token at level *l* is marked as valid 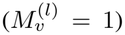 *if and only if* all constituent voxels across its theoretical receptive field are unmasked. The masked feature hierarchy *F*^*l*^ = *c*_*l*_ ⊙ *M* ^(*l*)^ is flattened and concatenated into a unified multi-scale spatial sequence *F*_*sp*_ = [*F* ^1^, *F* ^2^, *F* ^3^, *F* ^4^].

#### Bi-directional 3D deformable interaction and decoding

As illustrated in Fig. 3, spatial tokens *F*_*sp*_ and ViT representations interact across four contiguous blocks of transformer layers via 3D multi-scale deformable cross-attention [6, 41]:

1. **Spatial Injectors**: allow ViT tokens 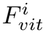 to query spatial tokens 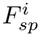 with learned 3D sampling offsets, injecting high-frequency spatial priors into the transformer backbone;
2. **Spatial Extractors**: enable spatial tokens 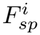 to query the subsequent ViT representations 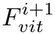, progressively refining the multi-scale feature pyramid with deep semantic context.

Unlike standard dense cross-attention, 3D deformable attention samples a compact set of adaptive key points per query, keeping the interaction efficient at full 3D resolution [41]. The refined spatial pyramid {*F* ^1^, *F* ^2^, *F* ^3^, *F* ^4^} is routed through a top-down Feature Pyramid Network (FPN) decoder [14] with progressive lateral fusion to generate voxelwise class logits *ŷ* = *f*_*θ*_(*x*) ∈ R^*C*×*H*×*W* ×*D*^.

On the labeled source domain *D*_*s*_, the network is supervised with combined cross-entropy and Dice loss:

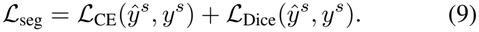

### 3.5. Domain-Adaptation Training Objective

The complete cross-domain adaptation model is jointly trained by optimizing source supervision, target pseudo-labeling, and multi-scale consistency regularizations:

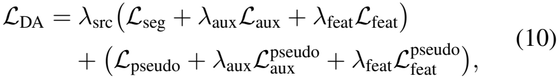

where *λ*_src_ balances source supervision against target self-training. Auxiliary loss *ℒ*_aux_ supervises global-view predictions against downsampled anatomy, and feature-consistency loss *ℒ*_feat_ enforces cosine alignment between local and global feature pyramids (supplementary gives both in full). A pure source-domain warmup prevents early confirmation bias before activating target pseudo-supervision with scheduled momentum *τ*.

## 4. Experiments

### 4.1. Experimental Setup

#### Datasets and cohorts

Our framework is developed and evaluated across three multi-center data sources: (1) **CRL-2025 Atlas & Dataset [3]:** From Boston Children’s Hospital, we utilize the *CRL-2025 T2w Atlas* (17 weekly 3D templates, GA 21–37 weeks, 37 transient-aware *tissueWMZ* classes) as our labeled source supervision *D*_*s*_, of which 7 WM-zone classes are central to this work – cortical plate, subplate, intermediate zone, proliferative zone, white matter, internal capsule, and ganglionic eminence – with subplate and intermediate zone merging into white matter after GA 32, once the two become indistinguishable on MRI. The underlying *CRL-2025 T2w Dataset* contributes 193 unlabeled scans to *D*_*u*_. (2) **CHOA Clinical Cohort:** 1,026 clinical scans from Children’s Healthcare of Atlanta (GA 15.0– 42.4 weeks, 1.5T/3.0T Siemens), providing 1,026 volumes to pretraining *D*_*u*_, 696 unlabeled volumes to target adaptation *D*_*t*_ (GA-stratified sampling), and 5 independent cases with 37-class expert ground truth for clinical test evaluation. (3) **MOMMA Clinical Cohort:** 84 multi-center clinical scans from the Prenatal Maternal Obesity and Neurodevelopment Study (GA 31.0–38.0 weeks, 3.0T Siemens), contributing 84 volumes to pretraining *D*_*u*_, 84 volumes to target adaptation *D*_*t*_, and 2 independent cases with 37-class expert ground truth for clinical test evaluation. All non-atlas scans are reconstructed to 1 mm isotropic resolution via NeSVoR [35].

#### Evaluation metrics

Following recent FeTA benchmarks [20], we evaluate spatial overlap (**Dice**), boundary distance (**HD95** in mm), volume similarity (**VS**), and **Euler number difference (ED)** to quantify topological plausibility (*e*.*g*., false handles and cavities) critical for downstream cortical surface extraction. In addition, to evaluate cross-site tissue-intensity distribution fidelity without manual annotation bias, we compute the 1-**Wasserstein distance (WD)** [22] between normalized intensity distributions of predicted structures and age-matched CRL-2025 atlas templates:

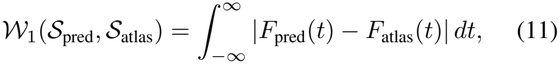

evaluated across 21 bilateral anatomical structures. All Dice/HD95 results are split into *non-transient* and *transient* (subplate [SP], intermediate zone [IZ], ganglionic eminence [GE]) groups.

#### Implementation details

Models are implemented in PyTorch [19] and trained on a single NVIDIA H100 NVL GPU (94 GB VRAM) using AdamW [15] with cosine annealing. **Stage 1** (pretraining) runs for 600 epochs (96^3^ crops, batch size 6, LR = 3 × 10^−4^, weight decay 0.05). **Stage 2** (adaptation) trains on 96^3^ crops (batch size 2: 1 source atlas volume, 1 GA-stratified target volume) for 450 epochs with a 10-epoch source warmup, EMA momentum schedule *τ* ∈ [0.99, 0.9999], and differential learning rates (1 × 10^−6^ for the ViT backbone, 5 × 10^−5^ for the adapter, decoder, and GA-Gate; weight decay 0.01). TorchIO [21] is used for 3D spatial (affine, elastic, bilateral-swapping flips) and intensity (*B*_1_ bias, noise) augmentations.

### 4.2. Comparison with State-of-the-Art

Tab. 1 compares our method against registration-based MAS [3], the GA-conditioned atlas baseline CFBA [28], off-the-shelf pretrained fetal segmentation tools, general-purpose supervised baselines, existing UDA methods, and a domain-randomization baseline (FetalSynthSeg [37]), evaluated on the combined CHOA and MOMMA test cohorts (7 subjects total) with the full 37-label scheme.

**Table 1.** Comparison against state-of-the-art methods on the CHOA/MOMMA clinical cohorts (37-label scheme, incl. transient compartments). VS: volume similarity; ED: Euler number difference. **Bold** indicates best performance; underline indicates second best.

|  |  | Dice (%) ↑ |  |  | HD95 (mm) ↓ |  |  | VS (%) ↑ |  |  | ED ↓ |  |  |
| Method | Type | Non-Trans. | Trans. | Overall | Non-Trans. | Trans. | Overall | Non-Trans. | Trans. | Overall | Non-Trans. | Trans. | Overall |
|---|---|---|---|---|---|---|---|---|---|---|---|---|---|
| CRL-2025-MAS [3] | Register | 75.26 | 75.02 | 75.18 | 1.84 | 1.96 | 1.89 | 87.17 | 92.01 | 88.26 | 0.75 | 2.45 | 1.20 |
| CFBA [28] | Cond. Atlas | 6.09 | 0.93 | 4.06 | 13.95 | 31.81 | 20.27 | 16.45 | 5.87 | 10.12 | 1.46 | 3.84 | 2.14 |
| FetalSEG [3] | Pretrained | 49.54 | 30.12 | 42.50 | 11.71 | 17.67 | 13.38 | 62.79 | 50.39 | 57.47 | 6.45 | 10.50 | 7.67 |
| BOUNTI-TR [24] | Pretrained | 41.93 | 55.03 | 46.88 | 3.71 | 4.58 | 4.14 | 49.49 | 66.58 | 52.67 | 1.06 | 4.18 | 1.98 |
| nnU-Net [12] | Supervised | 55.79 | 53.28 | 54.88 | 5.51 | 8.81 | 6.70 | 71.64 | 75.51 | 71.89 | 1.52 | 3.67 | 2.09 |
| SegResNet [17] | Supervised | 45.67 | 39.38 | 43.25 | 8.97 | 8.11 | 8.67 | 56.56 | 59.51 | 56.25 | 3.79 | 10.58 | 5.76 |
| UNet3D [7] | Supervised | 37.36 | 32.04 | 35.28 | 12.62 | 11.68 | 12.28 | 53.77 | 56.92 | 53.34 | 4.33 | 10.06 | 5.88 |
| DynUNet [12] | Supervised | 21.47 | 25.72 | 23.00 | 18.53 | 14.03 | 16.94 | 39.90 | 49.62 | 41.16 | 5.97 | 14.78 | 8.43 |
| ASC [36] | UDA | 75.57 | 70.90 | 73.87 | 1.83 | 2.65 | 2.12 | 86.01 | 87.03 | 85.33 | 0.72 | 1.46 | 0.86 |
| nnU-Net+TENT [31] | UDA | 56.43 | 53.86 | 55.49 | 5.41 | 8.41 | 6.49 | 71.93 | 75.80 | 72.23 | 1.53 | 3.75 | 2.15 |
| UPL-SFDA [33] | UDA | 21.07 | 13.96 | 18.13 | 16.39 | 28.68 | 21.21 | 29.33 | 34.91 | 28.41 | 7.83 | 14.99 | 10.10 |
| FetalSynthSeg [37] | Dom. Rand. | 60.78 | 49.95 | 56.78 | 3.60 | 4.34 | 3.86 | 77.43 | 79.20 | 76.96 | 1.56 | 4.59 | 2.27 |
| Ours (w/o DA) | – | 76.99 | 74.51 | 76.10 | 2.10 | 1.99 | 2.06 | 89.00 | 91.91 | 90.04 | 0.46 | 1.31 | 0.77 |
| **Ours** | UDA | **90.61** | **89.83** | **90.30** | **0.42** | **1.20** | **0.73** | **97.79** | **97.82** | **97.73** | **0.28** | **0.64** | **0.30** |

Our full model improves overall Dice by 15.1 points, reduces overall HD95 by 61.4%, and cuts topological error (ED) by 65.1% relative to the strongest baseline on each metric (CRL-2025-MAS [3], ASC [36]); on non-transient tissues alone, the absolute Dice gain over the strongest baseline is 15.0 points. All gains over the second-best baseline are statistically significant (paired Wilcoxon test on *N* = 229 3D structure pairs, *p <* 0.001). In contrast, prior conditional atlas baselines (*e*.*g*., CFBA [28]) collapse on fine-grained labels (Dice 4.06): originally tailored for 6 coarse tissues, their diffeomorphic atlas-warping suppresses delicate boundaries and predicts zero volume for 15 underrepresented classes (*e*.*g*., ganglionic eminence). Notably, even *without* domain adaptation, our source-only model (*Ours (w/o DA)*) already outperforms every baseline on Dice except CRL-2025-MAS [3] on the transient subgroup (75.02 vs. 74.51), indicating that the GA-conditioned self-supervised backbone and ViT-Adapter (Secs. 3.2 and 3.4) transfer well on their own; the GA-Gated adaptation stage then contributes the majority of the remaining gain, and disproportionately so on transient tissues (Sec. 4.3). Fig. 4 highlights this developmental fidelity: at GA 31w (Fig. 4A), competing baselines severely mislabel delicate laminar boundaries, whereas at GA 35w (Fig. 4B), they hallucinate counterfactual transient structures – predicting persistent phantom subplate and intermediate zones that have biologically regressed into white matter, causing extensive wrong-label errors (yellow). In contrast, our GA-conditioned framework respects neurodevelopmental chronology, accurately segmenting transient layers when present at GA 31w while suppressing phantom structures at GA 35w.

**Figure 4.**
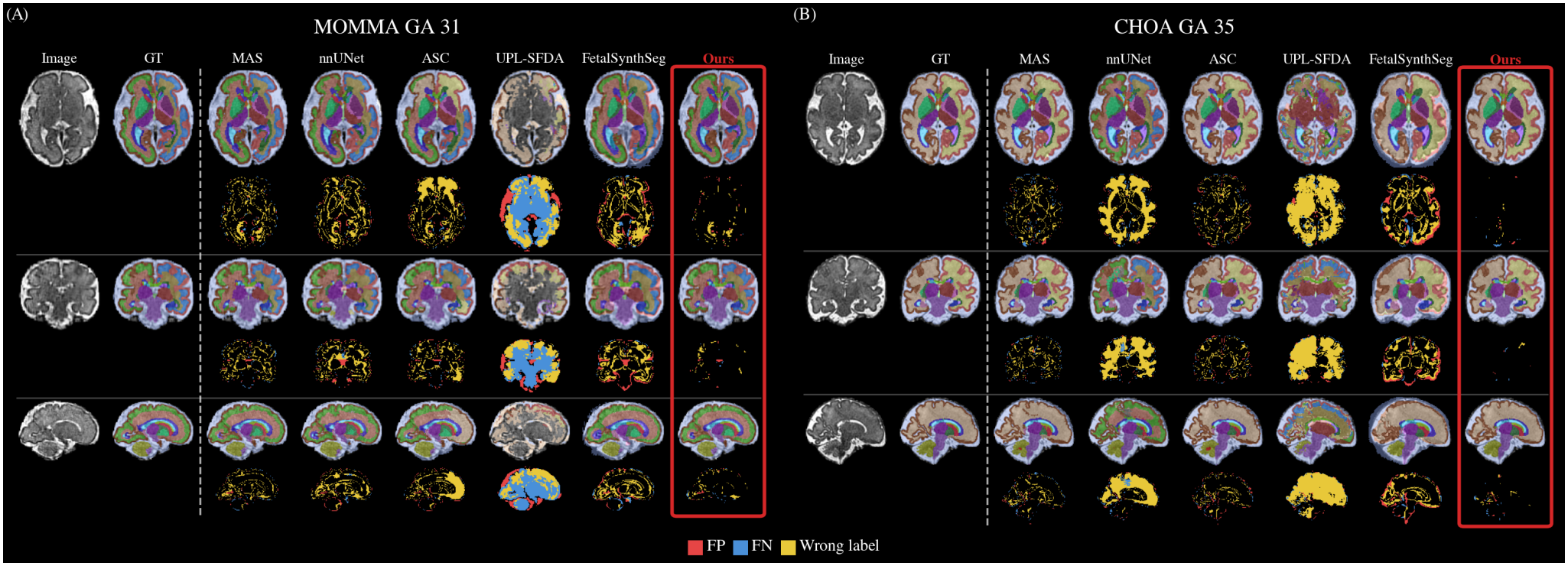
Qualitative comparison on two representative clinical cases: **(A)** MOMMA (GA 31 weeks) and **(B)** CHOA (GA 35 weeks), shown across axial, coronal, and sagittal views against competing baselines. Top row: predicted segmentations; bottom row: error maps (red: false positive [FP]; blue: false negative [FN]; yellow: wrong label). Baselines frequently hallucinate counterfactual transient structures (*e*.*g*., phantom subplate at GA 35w), whereas our predictions (boxed) faithfully track true developmental chronology.

#### Developmental consistency via Wasserstein transport

The Wasserstein transport distance W_1_ (Eq. (11)) complements Dice/HD95 by evaluating tissue-intensity distribution fidelity against age-matched atlas templates across 17 well-predicted structures (Fig. 5; full statistics in the supplementary). CFBA [28] and FetalSynthSeg [37] show the largest divergence (W_1_ = 0.09–0.14, 0.07–0.09). Ours achieves the lowest mean cost overall (W_1_ = 0.045 ± 0.033), a 13.7% reduction over the strongest fully-covered baseline (ASC [36], 0.052); baselines with missing predictions (*e*.*g*., UPL-SFDA [33]) report artificially low averages, since failures are excluded rather than penalized (supplementary breakdown).

**Figure 5.**
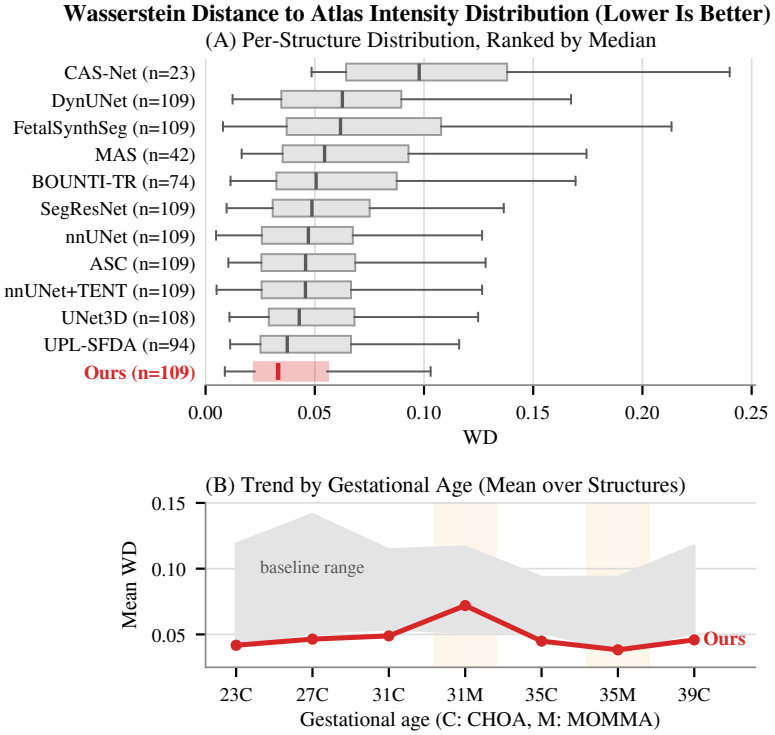
Wasserstein transport distance (*W*_1_, lower is better) between predicted tissue intensity distributions and age-matched atlas templates. **(A)** Per-structure *W*_1_ distributions across methods, ranked by median (*n*: evaluated structure count). **(B)** Mean *W*_1_ across the gestational timeline (GA 23–39w; C: CHOA, M: MOMMA) comparing our method (red) against the baseline range (gray). Our framework consistently achieves the lowest transport cost across all ages.

### 4.3. Ablation Study

Tab. 2 isolates the contribution of each component: the ViT-Adapter (Sec. 3.4), the GA pretext tasks used during self-supervised pretraining (Sec. 3.2), and the GA-Gate used during adaptation (Sec. 3.3).

**Table 2.**
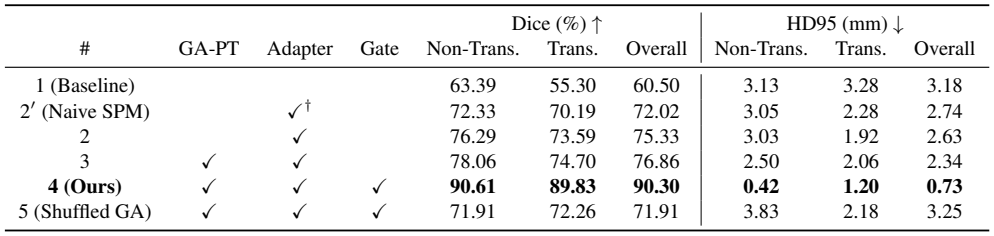
Ablation study on the CHOA/MOMMA cohorts. GA-PT: GA pretext tasks (regression + ordinal); Adapter: ViT-Adapter; Gate: GA-Gate. **Bold** indicates best performance. ^*†*^Naive (non-mask-aware) SPM.

#### Each component contributes, with GA-Gate dominating

Adding the ViT-Adapter alone (#1→#2) gains +14.8 Dice, confirming spatial detail is essential; replacing mask-erosion with naive SPM (row 2^*′*^) drops 3.31 Dice. GA pretext tasks add +1.5 Dice (#2→#3), while GA-Gate (#3→#4) provides the largest jump (+13.4 Dice overall), with disproportionate gains on transient tissues (+15.1 vs. +12.6 Dice).

#### GA signal matters, not just capacity

Shuffling GA labels during pretraining and gating (row #5) collapses Dice to 71.91 (below #3 w/o gate, 76.86), confirming gains stem from true developmental priors rather than added capacity.

## 5. Conclusions and Future Work

We presented a development-aware unsupervised domain adaptation framework for 3D whole-brain fetal MRI segmentation that conditions representation learning, fine-structure recovery, and pseudo-label generation on gestational age throughout the pipeline. Using only a public GA-indexed atlas for supervision without target-domain annotations, our method achieves state-of-the-art Dice, HD95, topological fidelity (ED), and Wasserstein consistency across two independent clinical cohorts, with largest gains on transient compartments (SP, IZ, GE). To our knowledge, this is the first framework to segment these structures in clinical fetal MRI without target-domain manual labels.

### Limitations & Future Work

Our evaluation cohorts (CHOA, MOMMA), like the CRL-2025 atlas, are drawn from typically developing fetuses; the clinical test set is limited to 7 subjects due to the scarcity of 37-class transient-aware expert annotations; and GA-Gate assumes reliable GA dating: our GA-shuffle ablation (Tab. 2) shows sensitivity to grossly wrong labels, but not to realistic ±1–2 week dating error [1]. A natural extension is pathological cases (*e*.*g*., ventriculomegaly), where GA-Gate’s priors may relax against atypical anatomy, potentially combined with pathology-agnostic domain randomization [23]. Code and models will be released upon acceptance.

## Data Availability

All data produced in the present work are contained in the manuscript. The CRL-2025 T2w fetal brain atlas and dataset used for source supervision are publicly available (Bagheri et al.). The CHOA and MOMMA clinical MRI data are not publicly available due to patient privacy restrictions.

https://dataverse.harvard.edu/dataverse/CRL2025Atlas

## Acknowledgments

This work was supported by NIH grants R00HD103912, R01HD121683, and R01MH133313 (Y.W.).

## Declarations

### Ethics statement

The Duke University Health System Institutional Review Board gave ethical approval for this work (Pro00113762). The CRL-2025 atlas and dataset are publicly available and were used in accordance with their terms of use.

### Data availability

The CRL-2025 T2w atlas and dataset are publicly available [3]. The CHOA and MOMMA clinical data are not publicly available due to patient privacy restrictions.

