## Supplementary Material for "Development-Aware Unsupervised Domain Adaptation for 3D Whole-Brain Fetal MRI Segmentation with Transient Structures"

### 1. Extended Implementation Details

Tab. 1 reports the loss weights, masking ratio, and ordinal GA thresholds used to produce all results in the main paper (Secs. 3.2 and 3.5), taken directly from the training configuration of the reported model. $\lambda_{\text{reg}}$ and $w_{\text{ord}}$ apply during **Stage 1** (pretraining, Eq. 5 of the main paper); $\lambda_{\text{src}}$, $\lambda_{\text{aux}}$, and $\lambda_{\text{feat}}$ apply during **Stage 2** (adaptation, Eq. 10 of the main paper). The masking ratio $r$ is shared across both stages.

| Symbol | Description | Value |
| --- | --- | --- |
| $r$ | Masking ratio (both stages) | 0.70 |
| $K$ | Ordinal GA bins | 5 |
| $\{\tau_k\}$ | Ordinal thresholds (weeks) | 24, 28, 32, 36 |
| $\lambda_{\text{reg}}$ | GA regression loss weight | 0.05 |
| $w_{\text{ord}}$ | Ordinal loss weight | 0.5 |
| $\lambda_{\text{src}}$ | Source-domain loss weight | 2.0 |
| $\lambda_{\text{aux}}$ | Auxiliary loss weight | 0.1 |
| $\lambda_{\text{feat}}$ | Feature-consistency loss weight | 0.05 |

Table 1. Loss-weight and pretext-task hyperparameters used to produce all reported results.

**Auxiliary loss $\mathcal{L}_{\text{aux}}$.** $\mathcal{L}_{\text{aux}}$ regularizes the shared decoder to remain accurate from global context alone. The global-view feature pyramid is channel-duplicated to match the decoder's expected input width, $[f_{\text{glob}} \oplus f_{\text{glob}}]$, standing in for the local-global fusion used at inference, and decoded into an auxiliary prediction $\hat{y}_{\text{glob}}^{\text{aux}}$. On the source domain, where the downsampled ground truth $y_{\text{glob}}$ is available, this is supervised with a combined Dice and cross-entropy loss,

$$\mathcal{L}_{\text{src}}^{\text{aux}} = \mathcal{L}_{\text{Dice+CE}}\big(\hat{y}_{\text{glob}}^{\text{aux}},\, y_{\text{glob}}\big), \tag{1}$$

using batch-averaged Dice with Laplace smoothing $10^{-5}$ and background excluded from the Dice term.

**Feature-consistency loss $\mathcal{L}_{\text{feat}}$.** $\mathcal{L}_{\text{feat}}$ enforces cosine alignment between the finest-scale local feature-pyramid representation $f_{\text{loc}}$ and the spatially cropped, resampled global representation $f_{\text{glob}}$ at the same location:

$$\mathcal{L}_{\text{feat}} = \frac{1}{BC} \sum_{i=1}^{BC} \left(1 - \frac{f_{\text{loc},i} \cdot f_{\text{glob},i}}{\|f_{\text{loc},i}\|\,\|f_{\text{glob},i}\|}\right), \tag{2}$$

where $B$ and $C$ denote the batch and channel dimensions, flattened into $BC$ paired feature vectors.

### 2. Baseline Implementation Details

For fair comparison, all baselines in Table 1 of the main paper strictly follow their original published architectures, optimizers, and training recipes, adapting only the output classes to our 37-label scheme. Retrained models share identical source supervision ($\mathcal{D}_s$, CRL-2025) and target adaptation data ($\mathcal{D}_t$, $n = 780$), while BOUNTI-TR and FetalSEG use official checkpoints directly.

**CRL-2025-MAS [3].** We register up to 3 age-matched CRL-2025 atlas templates (GA $\in [g-1, g+1]$) using ANTs SyN [2] (mutual-information affine followed by cross-correlation deformable stages). Warped atlas labels are fused via Probabilistic GMM STAPLE [1] ($16^3$ local window) with partial-volume correction. As MAS transfers only label classes defined in the atlas protocol, unrepresented structures are absent by construction.

**CFBA [8].** We retrain the FiLM-conditioned cGAN atlas generator with diffeomorphic registration [8] at $128{\times}128{\times}96$ on CRL-2025 atlas templates (60 epochs), widened to 37 classes. Optimization uses Adam ($\text{lr}_{\text{gen}} = 10^{-4}$, $\text{lr}_{\text{disc}} = 3 \times 10^{-4}$, $\beta_1 = 0$) with NCC, MSE, deformation smoothness, and adversarial losses.

**FetalSEG [3].** We evaluate the official DynUNet checkpoint (6 levels, 31.18M parameters, 32 native classes) [3] directly, remapping outputs to our 37-class scheme via Hungarian matching; unmapped classes receive zero volume.

**BOUNTI-TR [7].** We evaluate the official AttentionUNet checkpoint (25 native regions) [7] via sliding-window inference ($128^3$, 0.8 overlap) and remap its labels to the 37-class scheme; unmapped classes receive zero volume.

**nnU-Net [5].** We train nnU-Net v2 (3D fullres PlainConvUNet, patch $80{\times}96{\times}80$) [5] on the 37-class CRL-2025 atlas templates under default settings (poly-LR from 0.01, Dice+CE loss, 1000 epochs). Sliding-window inference uses 0.5 step with Gaussian weighting without test-time augmentation.

**SegResNet [6], UNet3D [4], and DynUNet [5].** These three MONAI baselines share the training configuration on the CRL-2025 atlas: SegResNet [6] (8 initial filters),

Table 2. Computational complexity comparison against a representative subset of methods in Table 1 of the main paper. Memory, FLOPs, parameter count, and inference time are measured per forward pass at each method's native inference input size; absolute FLOPs and latency are therefore not directly comparable across rows, though memory footprint and parameter count remain informative regardless of input size. All entries are direct measurements from the exact architecture and checkpoint used in Table 1, except [§]MAS: a classical multi-atlas registration pipeline (ANTs), not a learned model, with timing from production job logs.

| Method | Memory (MB) | FLOPs (G) | Params (M) | Inference (ms) |
| --- | ---: | ---: | ---: | ---: |
| CRL-2025-MAS [3] | N/A | N/A | N/A | ~618,000[§] |
| CFBA [8] | 1,376.8 | 256.45 | 4.22 | 169.22 |
| FetalSEG [3] | 2,350.1 | 2,134.71 | 31.18 | 27.97 |
| nnU-Net [5] | 668.6 | 1,054.47 | 16.56 | 5.68 |
| ASC [11] | 3,414.9 | 827.9 | 18.80 | 91.51 |
| FetalSynthSeg [12] | 6,340.6 | 1,549.57 | 7.97 | 20.64 |
| **Ours** | 5,925.9 | 5,051.82 | 350.35 | 155.54 |

UNet3D [4] (channels 8–64), and DynUNet [5] (filters 8–64, 4 levels). All train with AdamW (lr $= 10^{-3}$, weight decay $10^{-5}$), DiceCE loss, patch $80 \times 96 \times 80$, and 1000 epochs, selecting the checkpoint with best validation Dice.

**ASC [11].** We implement ASC [11] with a SegResNet backbone (32 initial filters) at $144^3$ resolution, trained via mean-teacher UDA (Adam, lr $= 10^{-4}$, 100 epochs, batch: 1 source + 2 target). Source data uses CRL-2025 atlas templates; target data uses the unlabeled target-adaptation set $\mathcal{D}_t$ ($n = 780$, combining CHOA and MOMMA). The loss combines source Dice with CutMix consistency.

**nnU-Net+TENT [9].** We apply test-time entropy minimization [9] to InstanceNorm affine parameters of the pretrained nnU-Net (Adam, lr $= 10^{-3}$, 1 step per window). Model state resets to baseline before each test subject.

**UPL-SFDA [10].** We train a 4-decoder rotation-ensembled 3D U-Net [10] ($32 \times 64 \times 64$ crop): source pretraining on CRL-2025 atlas templates (400 epochs, Adam, lr $= 0.01$), followed by source-free adaptation on the target-adaptation set $\mathcal{D}_t$ (CHOA and MOMMA, $n = 780$; 20 epochs, Adam, lr $= 10^{-4}$) via pseudo-label Dice and entropy minimization.

**FetalSynthSeg [12].** We train a 3D UNet (channels 32–512) [12] at $256^3$ (0.5 mm) for 37 classes using domain-randomized synthetic renders generated on-the-fly from the CRL-2025 atlas templates (Adam, lr $= 10^{-3}$, DiceCE loss, early-stopped at epoch 12).

Table 3. Mean Wasserstein transport distance $\mathcal{W}_1$ overall and across gestational-age bins, sorted best (lowest) to worst. $n_{\text{obs}}$: valid observations out of 109. Bins: 23–27w (CHOA GA23, GA27), 28–34w (CHOA GA31, MOMMA GA31), 35–39w (CHOA GA35, GA39, MOMMA GA35). **Bold** indicates best performance.

| Method | Overall $\mathcal{W}_1$ ($n_{\text{obs}}$) | 23–27w | 28–34w | 35–39w |
| --- | :---: | :---: | :---: | :---: |
| **Ours** | **0.0446** ± **0.033** (109) | **0.0448** | **0.0518** | **0.0394** |
| UPL-SFDA [10] | 0.0513 ± 0.039 (94) | 0.0549 | 0.0581 | 0.0449 |
| ASC [11] | 0.0517 ± 0.035 (109) | 0.0489 | 0.0625 | 0.0460 |
| nnU-Net [5] | 0.0534 ± 0.038 (109) | 0.0515 | 0.0625 | 0.0482 |
| nnU-Net+TENT [9] | 0.0540 ± 0.038 (109) | 0.0513 | 0.0629 | 0.0496 |
| UNet3D [4] | 0.0562 ± 0.043 (108) | 0.0475 | 0.0563 | 0.0623 |
| SegResNet [6] | 0.0610 ± 0.049 (109) | 0.0507 | 0.0642 | 0.0661 |
| BOUNTI-TR [7] | 0.0619 ± 0.038 (74) | 0.0641 | 0.0761 | 0.0500 |
| CRL-2025-MAS [3] | 0.0666 ± 0.043 (42) | 0.0564 | 0.0828 | 0.0626 |
| DynUNet [5] | 0.0692 ± 0.042 (109) | 0.0682 | 0.0690 | 0.0701 |
| FetalSynthSeg [12] | 0.0798 ± 0.060 (109) | 0.0858 | 0.0837 | 0.0727 |
| CFBA [8] | 0.1128 ± 0.055 (23) | 0.1372 | 0.1147 | 0.0898 |

### 3. Computational Complexity Comparison

Tab. 2 reports the computational footprint of representative methods from Table 1 of the main paper. Our full model is heavier than lightweight supervised baselines (*e.g.*, nnU-Net: 16.56M params), reflecting the capacity of the ViT backbone, dual-scale ViT-Adapter, and GA-Gate (350.35M params, 5,051.82 GFLOPs at $96^3$ patch). This capacity underlies the developmental-fidelity gains in Sec. 4.2; despite the cost, inference remains practical at 155.54 ms per patch – orders of magnitude faster than multi-atlas registration (CRL-2025-MAS, ~10.3 min/subject) and in line with other high-capacity baselines at their native input sizes, *e.g.* ASC (91.51 ms at $144^3$), FetalSynthSeg (20.64 ms at $256^3$), and CFBA (169.22 ms at $128 \times 128 \times 96$).

### 4. Wasserstein Transport Distance: Full Statistics

Tab. 3 reports the full per-method and per-GA-bin statistics underlying Fig. 5 of the main paper, computed from 17 structures with sufficient predicted voxels for reliable estimation (4 excluded for sparse-voxel issues), non-null observations only.

Ours attains the lowest mean transport cost overall and across every GA bin (Tab. 3), including the 28–34w bin where error is highest due to active transient remodeling. Note that $n_{\text{obs}}$ varies because UPL-SFDA, BOUNTI-TR, MAS, and CFBA omit predictions for some structures (excluded from means). Among methods with complete coverage (109 pairs), ASC is the strongest baseline.

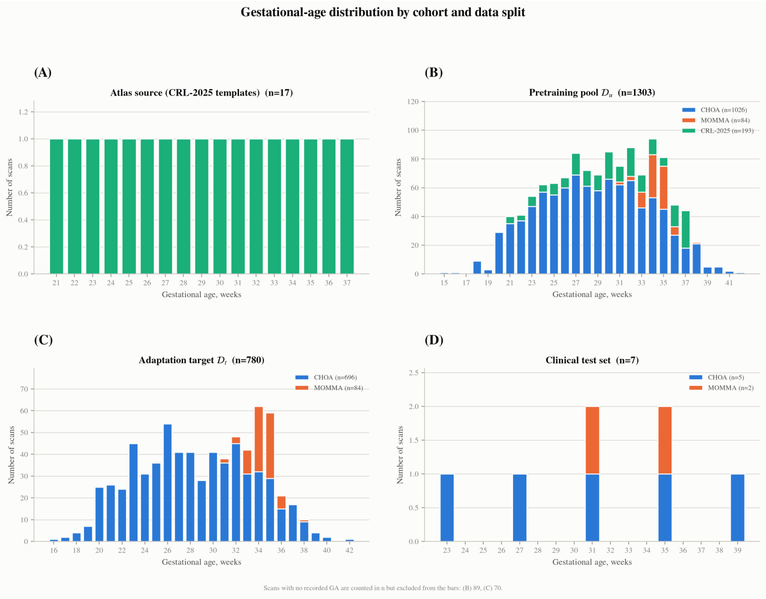


Figure 1. Gestational-age (GA) distribution across cohorts and splits (Sec. 4.1). **(A)** Weekly CRL-2025 atlas templates ($\mathcal{D}_s$, $n = 17$, GA 21–37w). **(B)** Pretraining pool $\mathcal{D}_u$ ($n = 1303$: CRL-2025 $n = 193$, CHOA $n = 1026$, MOMMA $n = 84$). **(C)** Target-adaptation set $\mathcal{D}_t$ ($n = 780$: CHOA $n = 696$, MOMMA $n = 84$). **(D)** Held-out clinical test cases ($n = 7$: CHOA $n = 5$, MOMMA $n = 2$) with expert 37-class ground truth. Panels (B) and (C) include test-case scans without labels; annotations in (D) are strictly for evaluation.

### 5. Gestational-Age Distribution Across Cohorts and Splits

Fig. 1 visualizes GA coverage across splits (Sec. 4.1 of main paper): atlas templates (A) span 21–37w weekly, clinical pretraining/adaptation cohorts (B, C) cover 15–42w, and held-out test cases (D) sample GA 23–39w across early and late developmental extremes.

[8] Johannes Tischer, Patric Kienast, Marlene Stümpflen, Gregor Kasprian, Georg Langs, and Roxane Licandro. Conditional fetal brain atlas learning for automatic tissue segmentation. *arXiv preprint arXiv:2508.04522*, 2025. 1, 2

[9] Dequan Wang, Evan Shelhamer, Shaoteng Liu, Bruno Olshausen, and Trevor Darrell. TENT: Fully test-time adaptation by entropy minimization. In *ICLR*, 2021. arXiv:2006.10726. 2

[10] Jianghao Wu, Guotai Wang, Ran Gu, Tao Lu, Yinan Chen, Wentao Zhu, Tom Vercauteren, Sébastien Ourselin, and Shaoting Zhang. UPL-SFDA: Uncertainty-aware pseudo label guided source-free domain adaptation for medical image segmentation. *IEEE Trans. Med. Imag.*, 42(12):3932–3943, 2023. 2

[11] Zihang Xu, Haifan Gong, Xiang Wan, and Haofeng Li. ASC: Appearance and structure consistency for unsupervised domain adaptation in fetal brain MRI segmentation. In *MICCAI*, pages 325–335. Springer, 2023. 2

[12] Vladyslav Zalevskyi, Thomas Sanchez, Margaux Roulet, Jordina Aviles Verdera, Jana Hutter, Hamza Kebiri, and Meritxell Bach Cuadra. Improving cross-domain brain tissue segmentation in fetal MRI with synthetic data. In *MICCAI*, pages 437–447. Springer, 2024. 2
